# Intermittent Hypoxia and Hyperoxia in Preterm Infants: A Ten-Year Single-Centre Cohort Study

**DOI:** 10.64898/2026.12.17.26370807

**Authors:** Robert J. Halliday, Murray K. Hinder, Sabrina Schaly, Alistair L. McEwan, Mark B. Tracy

## Abstract

**Background:** Preterm infants frequently exhibit intermittent hypoxia (IH) in the first weeks of life. Previous studies have used variable thresholds, involved small samples with limited recording time, and mostly reported only episode frequency, not depth, duration or burden.

**Methods:** Infants born < 34 weeks gestational age (GA) in a single Neonatal Intensive Care Unit between January 2014 and December 2023 were included. A custom algorithm extracted IH episodes (SpO2 < 80% for at least 10 seconds) from continuous pulse oximetry sampled every second, with burden calculated as the area between the 80% threshold and the saturation curve. Hyperoxia (SpO2 > 95% for ≥ 10 seconds) was extracted similarly. Episode data were linked to patient data and analysed using mixed-effects models.

**Results:** 1,803 infants had 614,872 IH episodes. Median duration was 21 seconds (Q1 17, Q3 27) and median depth 73.5% (Q1 71.0, Q3 75.0). Daily episodes peaked at 27 weeks postmenstrual age (PMA), then declined. Bradycardia accompanied 11.5% of episodes, with greater duration, depth and burden. Daily episodes were 14% fewer on ventilated days (rate ratio 0.86, 95% CI 0.81–0.90), varying by GA and PMA. Daily hypoxia burden increased more than proportionally with episode count (exponent 1.13, 95% CI 1.12 to 1.14). Doubling episodes increased burden 2.2-fold. There were 11,620,330 hyperoxia episodes, with a median of 303 per day (Q1 132, Q3 422) and a median duration of 35 seconds (Q1 30, Q3 44). Daily hyperoxia episodes increased progressively with PMA

**Conclusions:** IH varied with both GA and PMA, and burden rose faster than episode frequency. This study demonstrates a feasible method for automated detection and quantification of IH in large populations.

## Introduction

Of all the molecules present in the preterm infant, oxygen holds a unique and essential role. While there are anecdotal accounts of newborn infants surviving for days in the absence of food and fluid, a lack of oxygen for only a few minutes can result in death or severe disability [1, 2]. Reports of the major causes of perinatal mortality indicated the importance of perinatal hypoxia [3], and the role of hypoxia accompanied by ischaemia is well established as a major cause of death and disability [4].

In utero, the fetus is adapted to a relatively low partial pressure of oxygen, which is very similar to that experienced on the summit of Mount Everest [5]. Following birth, the arterial oxygen tension and associated oxygen saturation increase progressively to approximately 96% in term infants by around 10 minutes, with preterm infants achieving this target more slowly [6].

Whereas the healthy term infant and a proportion of preterm infants do not require respiratory support in the form of positive pressure and/or supplemental oxygen, a significant proportion, particularly those less than 32 weeks gestation, do. While it would be reasonable to conclude that oxygen saturation exhibited in the healthy group is appropriate, it is less clear what specific oxygen saturation targets should be for those receiving respiratory support. Considerable effort has been expended in determining the optimum oxygen saturation target in preterm infants. There is a concept of balance where insufficient oxygen may affect neurodevelopment, and excessive oxygen may contribute to retinopathy and inflammation-mediated tissue damage in the lungs and gut [7]. Despite several multi-centre trials conducted to answer this question, the optimum oxygenation target has yet to be established [8-11].

The NeOProM [12] prospective meta-analysis of SUPPORT, BOOST-II and COT, which collectively enrolled 4,965 infants, compared a low (85–89%) with a high (91–95%) oxygen target. The relative risks for mortality and necrotising enterocolitis were lower in the high target group, while there was a reduction in severe retinopathy in the low target group. There was no difference found in patent ductus arteriosus, bronchopulmonary dysplasia or brain injury. Following the NeOProM trials, SpO2 targets of 90–95% are now generally recommended.

One of the persisting difficulties in these trials was the overlap in oxygen saturation between the two groups. Although the groups were blinded, there was considerable variation in the measured saturation with substantial periods spent outside the target range. For the BOOST-II trials, the low group spent approximately 20% of the time within the target range and the high group spent around 32% of the time in the target range [13].

Immature lung function and regulation of respiration lead to variation in oxygen saturation, resulting in episodes of intermittent hypoxia (IH). This has been implicated as a multi-factorial contributor associated with adverse outcomes including intraventricular haemorrhage, chronic lung disease, necrotising enterocolitis and retinopathy of prematurity [14, 15]. Whether it acts as a correlate or a causal factor remains unresolved. Animal models provide biological plausibility for a causal role, but human observational data have not established causality [16]. If IH is causal, then modification by careful oxygen targets and caffeine should provide a measurable benefit. While there are demonstrated improvements in many important outcomes following caffeine therapy, the precise mechanisms have not been firmly established [17].

Studies to date have been limited by signal fidelity, small sample sizes [18, 19], the lack of data storage and analysis infrastructure [20] and variations in oximeter hardware and software [21]. The advent of high-fidelity physiological signal recording enables monitoring of variations in vital signs that previously would have been difficult to acquire or would have gone unnoticed by clinical observers [22]. While observational studies have a limited ability to assign causation, the ability to accurately measure fluctuations in oxygenation may provide an important marker for prediction. We have approached the problem with a large dataset coupled with an algorithm to automatically detect and quantify episodes of hypoxia and hyperoxia.

Much of the published IH research uses varying definitions regarding episode thresholds in both oxygen saturation and duration. Many clinical trials have used an oxygen saturation threshold as low as 80%, although this differs from usual alarm settings (< 90%) and the American Academy of Pediatrics target range (90–95%) [23]. Duration thresholds vary between 10 seconds and 60 seconds.

Most studies report only the frequency of episodes without additional measures. In addition to the frequency of episodes, each episode can be further characterised by the duration, depth of desaturation and a cumulative measure of hypoxia burden as determined by area under the curve.

In addition to capturing and classifying IH it is necessary to link these data with a clinical dataset containing patient characteristics as well as important short term clinical outcomes. There are a number of recent publications that have suggested a link between IH and morbidity [24]. If a significant correlation can be demonstrated, then interventions designed to prevent or reduce IH could be investigated with the potential for improvement.

## Methods

The Neonatal Intensive Care Unit (NICU) located at Westmead Hospital, Sydney, Australia, is equipped with a system that continuously records physiological signals from 24 NICU beds. The system has been in continuous operation since late 2013.

Signals were obtained from bedside monitors (Philips Medical MP70) using Masimo SET modules (MMS M3001A). From May 2023 the monitors were upgraded to Philips IntelliVue MX850 with Masimo SET Rainbow modules. The pulse oximetry averaging time in both systems was 8 seconds. Oximetry data were captured and exported at 1 Hz using IXTrend software (Ixellence GmbH, Germany) and stored in a compressed format in a central server.

### Signal extraction

To extract the signal data in an efficient manner, a custom software library was developed using C# .NET (Microsoft) and deployed as a SQL CLR assembly on the analysis server. The application made use of asynchronous technology to stream data in a continuous fashion as well as provide an interface that extended the SQL Server’s table function interface. This approach not only provides a high-performance process for data retrieval but also permits connection to the data source by any software client that makes use of SQL.

### Performance

Benchmarking was undertaken in order to ascertain the speed of data retrieval (Table 1). A random set of 24 infants were selected from which both numeric and waveform data were extracted. Extraction was limited to 1 million numeric records and 10 million waveform records for each patient for feasibility. For each data type the extraction was run in parallel in order to simulate the real-world scenario of an intensive care unit with 24 active beds. Data rates are expressed as rows per second for individual infants. The sampling frequencies were 1 Hz for numeric data and 500 Hz for waveform data.

**Table 1.**
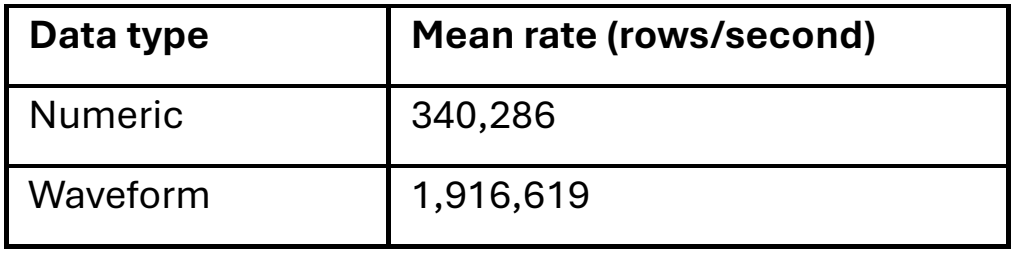
Data extraction rates (rows/second)

### Clinical data

In addition to physiological data, the NICU participates in a state-wide clinical audit system which populates an Australasian data set used for clinical audit and benchmarking. Regular reports are published by the Australian and New Zealand Neonatal Network (ANZNN) [25]. The data collection has operated since the late 1980s, with a refined, more granular system introduced in 2007. A subset of data was extracted from this dataset for infants admitted to Westmead Hospital, which were matched with physiological data to provide risk factors and outcomes. The time frame was from January 2014 until December 2023, which provided a decade of potential subjects that coincided with the commencement of routine physiological data capture.

The clinical data items used in this study included date of birth, gestational age (GA) measured as completed weeks and postmenstrual age (PMA) which was calculated for each episode from the days elapsed since birth corrected for GA. Ventilation indicates invasive ventilation provided via an endotracheal tube either as conventional mechanical ventilation or high frequency oscillation and excludes non-invasive support such as BiPAP and CPAP.

Potential candidates were identified from the clinical data by selecting those admitted between January 2014 and December 2023 with a gestation of less than 34 weeks. These were then matched with the physiological data to determine if signal records were available. Once this match was generated a de-identified dataset was established by initially matching the data sets via a common key and then generating a unique surrogate key. The data tables in the study database were then populated with this surrogate key, and the original identifying key was not included in the resulting dataset. Data were collated up to and including 36 weeks PMA.

### Physiological dataset

A custom-built algorithm, using the logic of a finite state machine, was used to traverse the sequential oxygen saturation values for each patient to detect episodes of either hypoxia or hyperoxia. Although there is no standard definition of IH episodes, two recent studies have adopted a fall in oxygen saturation to < 80% with a minimum duration of 10 seconds [26, 27]. The same limits were used in this study. Heart rate and blood pressure were also extracted during detected episodes. Hyperoxia episodes were those with an oxygen saturation > 95% for a minimum of 10 seconds. Bradycardia was defined as a heart rate of less than 100 beats/min.

Mean arterial pressure (MAP) was measured invasively via an indwelling arterial catheter and recorded during the hypoxia event. Because episodes occurred from birth up to 36 weeks PMA, and expected MAP rises with both gestational and postnatal age [28, 29], a fixed threshold was considered inappropriate.

Hypotension was defined as a MAP (mmHg) below the sum of the infant’s gestational age at birth (weeks) and postnatal age (weeks). This definition extends the definition widely used in clinical practice and recommended by the British Association of Perinatal Medicine Joint Working Group [30].

### Algorithm design

The detection algorithm was implemented using a finite state machine (Figure 1). The finite state machine started in the “In Limit” state and inspected the next oxygen saturation value in the sequence. While the values remained within the preset limits, the state machine would continue reading values. If a value crossed the limit, then the machine state was changed to either the hyperoxia or hypoxia state. In these states, values were read until there was a return to a value within limits. Values were compared with the current maximum or minimum value, and the maximum or minimum would be adjusted if a new extreme value was observed. The duration counter was also incremented. When the state changed back to within limits, and the duration threshold had elapsed, the maximum or minimum saturation was recorded into a data table along with start time, duration and episode type indicating whether this was a hypoxia or hyperoxia episode. If discontinuity was detected due to a missing value in the data stream then recording of the current episode was abandoned. This approach was chosen because the algorithm only ever moves forward over the data in a continuous fashion, which lends itself to near-real-time implementation should that be desirable in future applications.

**Figure 1.**
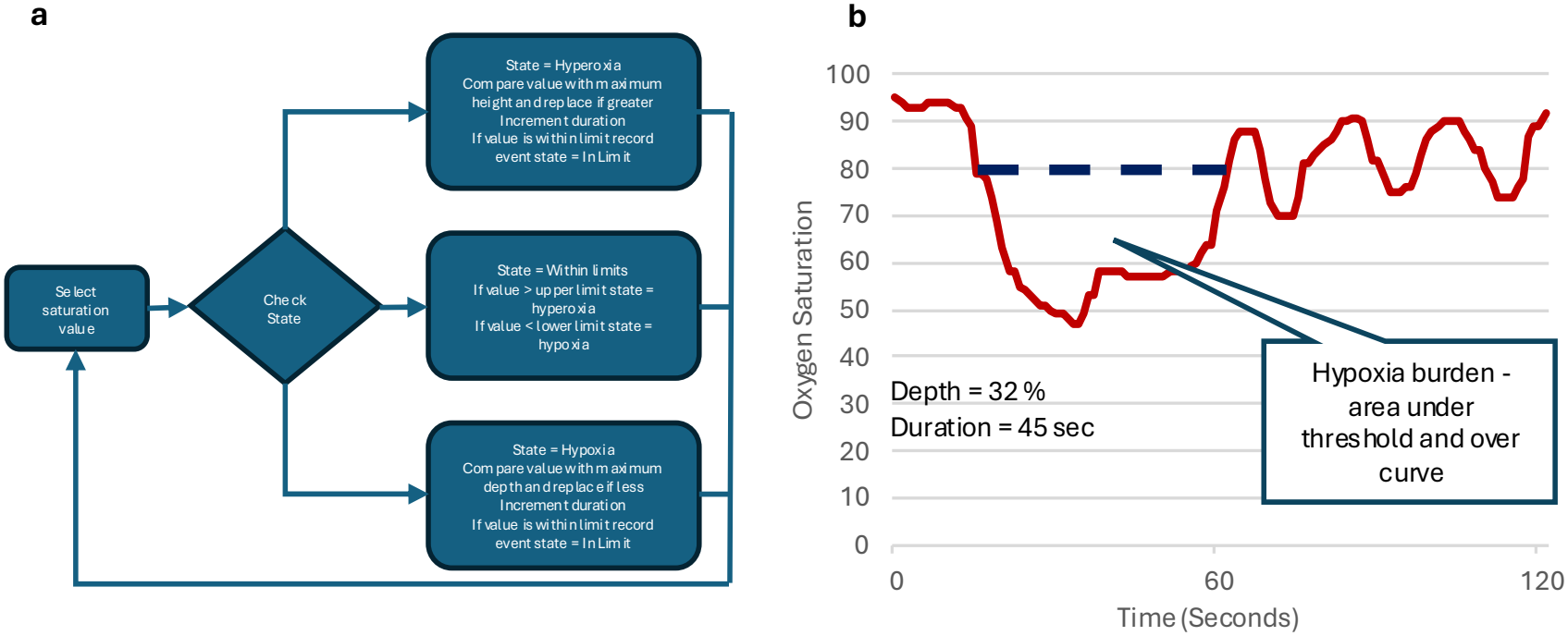
Episode detection algorithm and hypoxia burden calculation. **a** Finite state machine used to detect episodes of hypoxia and hyperoxia from sequential oxygen saturation values. **b** Example hypoxia episode showing depth, duration and hypoxia burden, calculated as the area between the 80% saturation threshold and the oxygen saturation curve.

For each episode the duration, depth of desaturation and a cumulative hypoxia burden was calculated with the latter being the area under the curve outlined by the oxygen saturation curve and hypoxia threshold. The area was calculated by summing the difference between saturation values and the hypoxia threshold over the duration of the episode to give a composite measure of percent-seconds. A similar calculation was made for hyperoxia episodes. The algorithm was checked by visual inspection, by the lead author, against 100 randomly selected detected episodes each of hypoxia and hyperoxia. In all cases the onset, nadir or peak, and duration were accurate, with onset differing by 1 second or less. Episodes of rebound hyperoxia were identified by pairing each hypoxia episode with a hyperoxia episode starting within 60 seconds of its end. For each pair a rebound duration ratio (hyperoxia duration divided by hypoxia duration) was calculated and summarised as a median, with unpaired hypoxia episodes excluded.

### Statistical analysis

The frequency of hypoxia or hyperoxia episodes was calculated for each day for each patient. Similarly cumulative burden was aggregated for each patient day. Because infants contributed multiple days of observation, daily counts were not treated as independent. Instead, 95% confidence intervals for each stratum median were estimated using a nonparametric cluster bootstrap (percentile method) with infants as the resampling unit. Resampling was performed 5,000 times. The 2.5^th^ and 97.5^th^ percentiles of the bootstrap distribution were taken as confidence limits. Differences between group medians (episodes with vs without bradycardia, and hypoxia vs hyperoxia) were estimated as the difference of the stratum medians, with 95% confidence intervals from the same cluster bootstrap (infants as the resampling unit, 5,000 resamples). A difference was considered significant when its 95% confidence interval excluded zero. The same approach was used to compare daily episode frequency between infants with and without invasive ventilation, within gestational age and postmenstrual age strata.

Hypoxia episodes were counted for each infant-day, separately for those with and without bradycardia (heart rate <100 beats/min), and the two rates were compared using a negative binomial mixed model with bradycardia status as a fixed effect and random intercepts for infant and for infant-day nested within infant, with results reported as rate ratios with 95% confidence intervals.

The association between ventilation status and the daily number of hypoxia episodes was assessed using a negative binomial generalised linear mixed-effects model with a random intercept for infant to account for repeated daily observations. Results are reported as rate ratios with 95% confidence intervals. Daily hypoxia burden was modelled against daily episode count using a gamma mixed model (log link) with postmenstrual age as a covariate and random intercepts and slopes by infant (glmmTMB); the log-count coefficient is reported as a scaling exponent, where 1 indicates burden proportional to episode count.

All statistical calculations were undertaken using R version 4.5.1 (2025) [31]. The negative binomial generalised linear mixed-effects models were fitted using R package glmmTMB 1.1.14 [32].

### Ethics

The study was conducted with the approval of the Sydney Children’s Hospitals Network Human Research Ethics Committee (2021/ETH00824). As the data were de-identified consent was waived.

## Results

A total of 1,803 infants, born < 34 weeks gestation with matching physiological data, were admitted between 3^rd^ January 2014 and 31^st^ December 2023. The mean recording duration per patient was 542 hours (95% CI 515, 571) with a total recording time of 978,307 hours. Missing value prevalence was 0.13% (95% CI 0.10, 0.17). Patient characteristics for sex, gestational age (GA) and birthweight (BW) are shown in Table 2.

**Table 2.** Patient Characteristics.

| Characteristic | (N=1,803) |
|---|---|
| Sex |  |
| F | 806 (44.7%) |
| M | 997 (55.3%) |
| GA (weeks) |  |
| Mean (SD) | 29.7 (2.7) |
| Median (Min, Max) | 30.0 (23.0, 33.0) |
| BW (grams) |  |
| Mean (SD) | 1425 (503) |
| Median (Min, Max) | 1395 (410, 4524) |

There were 614,872 episodes of IH identified. The median frequency of IH was 5 per day (Q1 1, Q3 19) with median duration 21 seconds (Q1 17, Q3 27) and median depth 73.5% (Q1 71.0, Q3 75.0). A cumulative hypoxia burden measure was calculated for each episode. These characteristics are depicted in Figure 2.

**Figure 2.**
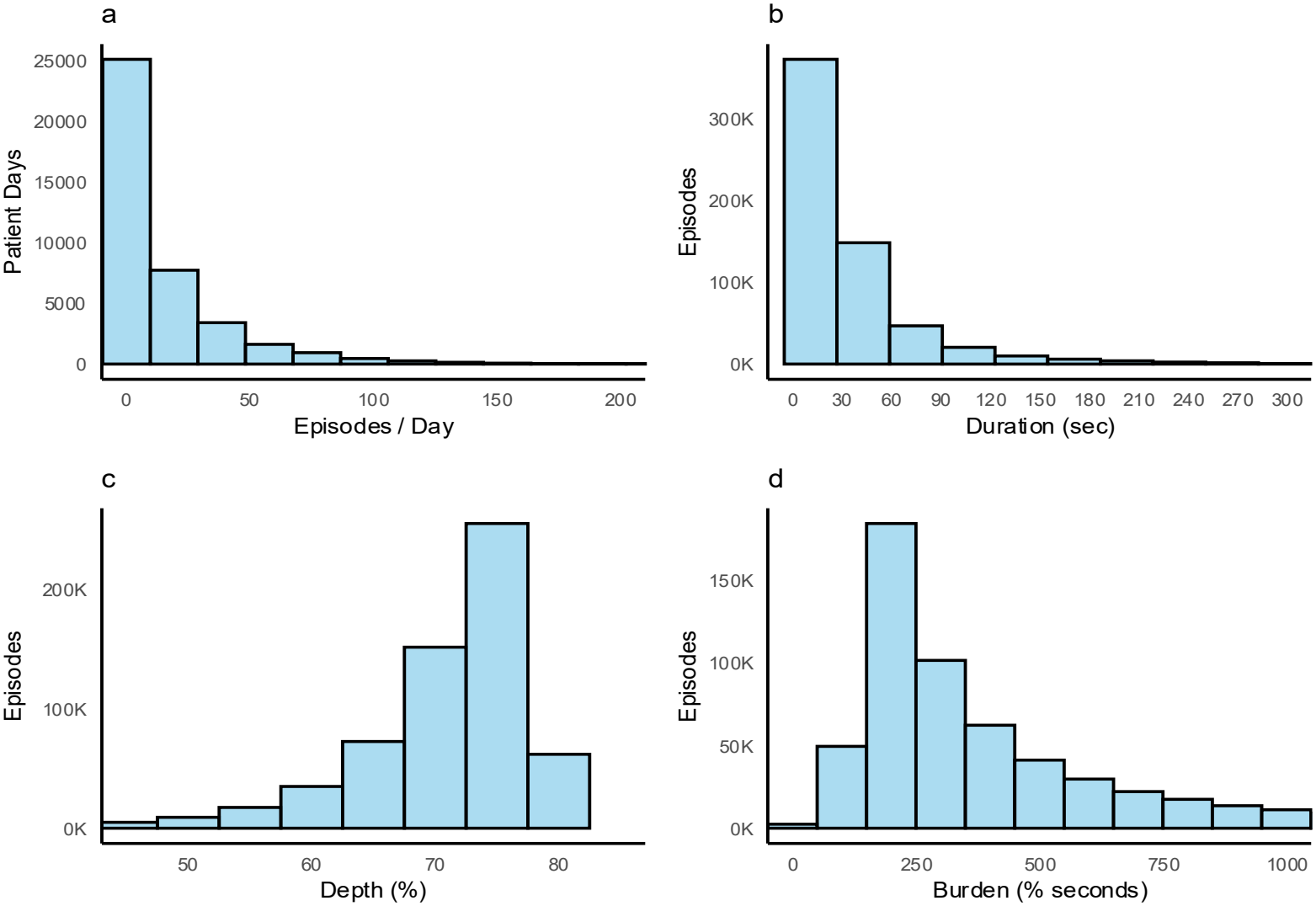
Characteristics of intermittent hypoxia episodes in the cohort. **a** Daily episodes of intermittent hypoxia (IH) per patient-day. **b** IH episode duration. **c** IH episode depth (nadir oxygen saturation). **d** Hypoxia burden per episode (percent-seconds).

Across 30,889 infant-days from 1,577 infants who had at least one hypoxia episode in the day, daily hypoxia burden increased more than proportionally with the number of daily episodes. In a Gamma mixed model with a log link, the scaling exponent for daily episode count was 1.13 (95% CI 1.12 to 1.14).

Doubling the number of episodes in a day was associated with a 2.19-fold increase in burden. At a given episode count, burden decreased by 6.2% for each additional week of postmenstrual age (ratio 0.938, 95% CI 0.936 to 0.941). The relationship varied between infants: the model-estimated 95% range was 0.88 to 1.38 for the exponent, and 0.66 to 1.52 times the typical value for burden at an average episode count. Including a random slope substantially improved model fit compared with a random intercept alone (likelihood ratio χ^2^ = 754, 2 df, p < 0.001). These findings indicate that although burden was strongly associated with episode count, the burden accompanying a given number of episodes differed between infants and with maturity.

Bradycardia, defined as a heart rate less than 100 beats/min, accompanied 11.5% of episodes. Hypoxia events without bradycardia occurred more frequently than events with bradycardia (rate ratio 8.30, 95% CI 8.15–8.47; p < 0.001), based on a negative binomial mixed model with random intercepts for infant and infant-day. Hypoxia events with bradycardia reached a lower nadir SpO_2_ than those without (model-estimated 65.3% vs 72.4%; ratio 0.90, 95% CI 0.900–0.902; p < 0.001). Events with bradycardia lasted longer than those without (model-estimated 47.1 vs 28.2 s; ratio 1.67, 95% CI 1.66–1.68; p < 0.001). Of the 614,872 hypoxia episodes there were 19,399 where invasive arterial blood pressure was available. Of these there were 1,404 episodes of hypotension (7.2%). Because of the low prevalence further analysis was not performed.

Overall, there was greater frequency and greater variation in the number of episodes per day with decreasing gestation as well as a pattern of increasing episodes with increasing PMA peaking at 27 weeks, followed by a decline. This pattern was not seen in episodes associated with bradycardia or hypotension. The cohort is not constant across PMA since infants born after 27 weeks enter the analysis only from their birth onward resulting in a progressively different and more mature subset of infants than the 27-week peak.

There was a significant difference in the frequency of daily IH between those infants receiving invasive respiratory support compared with those who were not which varied by gestation and PMA (Figure 3). After adjusting for within-infant clustering, the daily rate of hypoxia episodes was 14% fewer on ventilated days than on non-ventilated days (rate ratio 0.86, 95% CI 0.81 to 0.90, p < 0.001).

**Figure 3.**
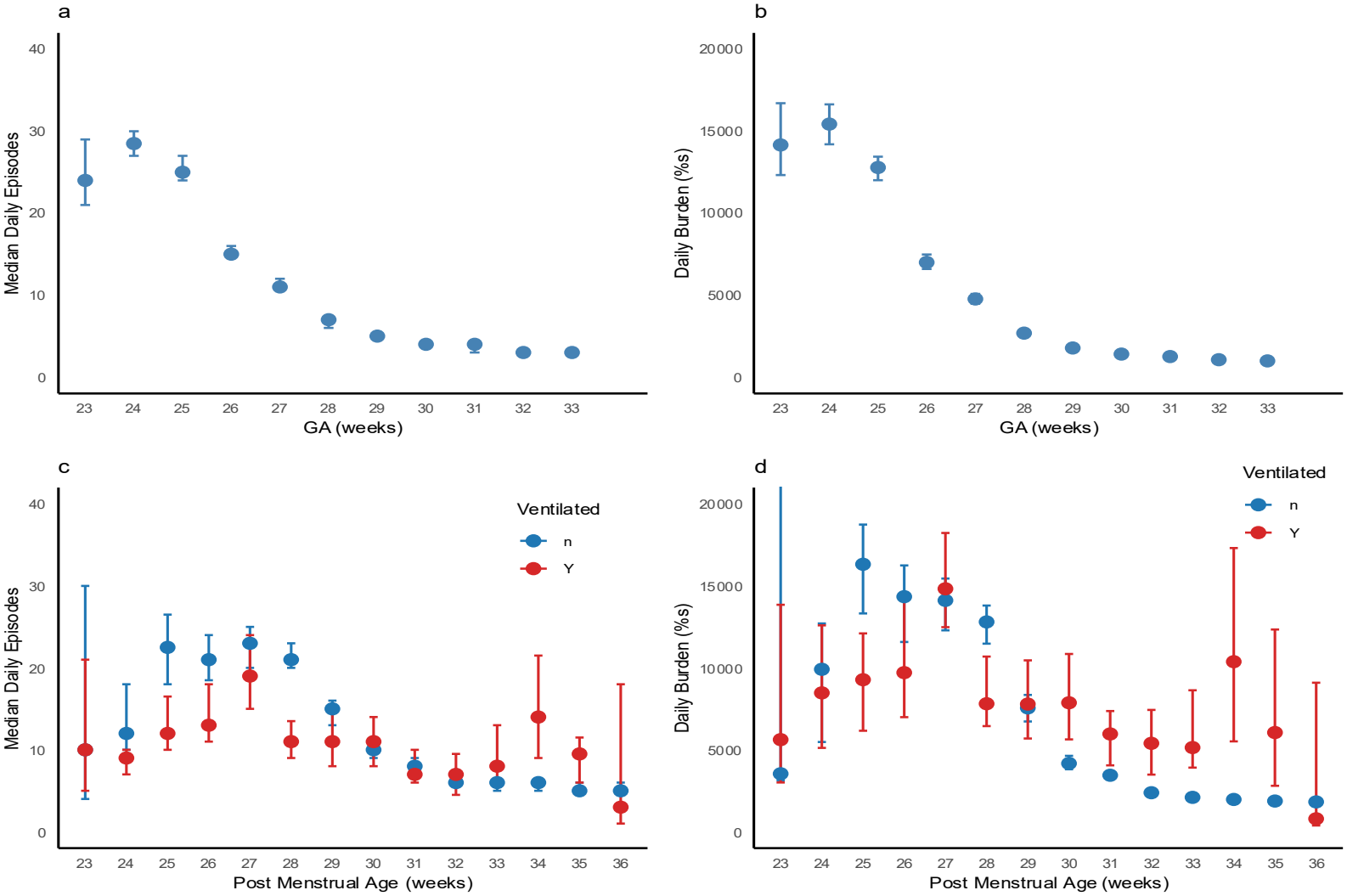
Hypoxia episode characteristics by gestational age and postmenstrual age. **a** Median daily hypoxia episodes by GA. **b** Daily hypoxia burden by GA. **c** Median daily hypoxia episodes by PMA, by ventilation status. **d** Daily hypoxia burden by PMA, by ventilation status. Points show medians and error bars show 95% confidence intervals estimated by cluster bootstrap with infants as the resampling unit. GA gestational age, PMA postmenstrual age.

Hyperoxia episodes were more frequent than hypoxia episodes with 11,620,330 hyperoxia episodes compared with 614,872 hypoxia episodes. The median number of daily hyperoxia episodes was 303 per day (Q1 132, Q3 422). Median duration was 35 seconds (Q1 30, Q3 44) (Figure 4).

**Figure 4.**
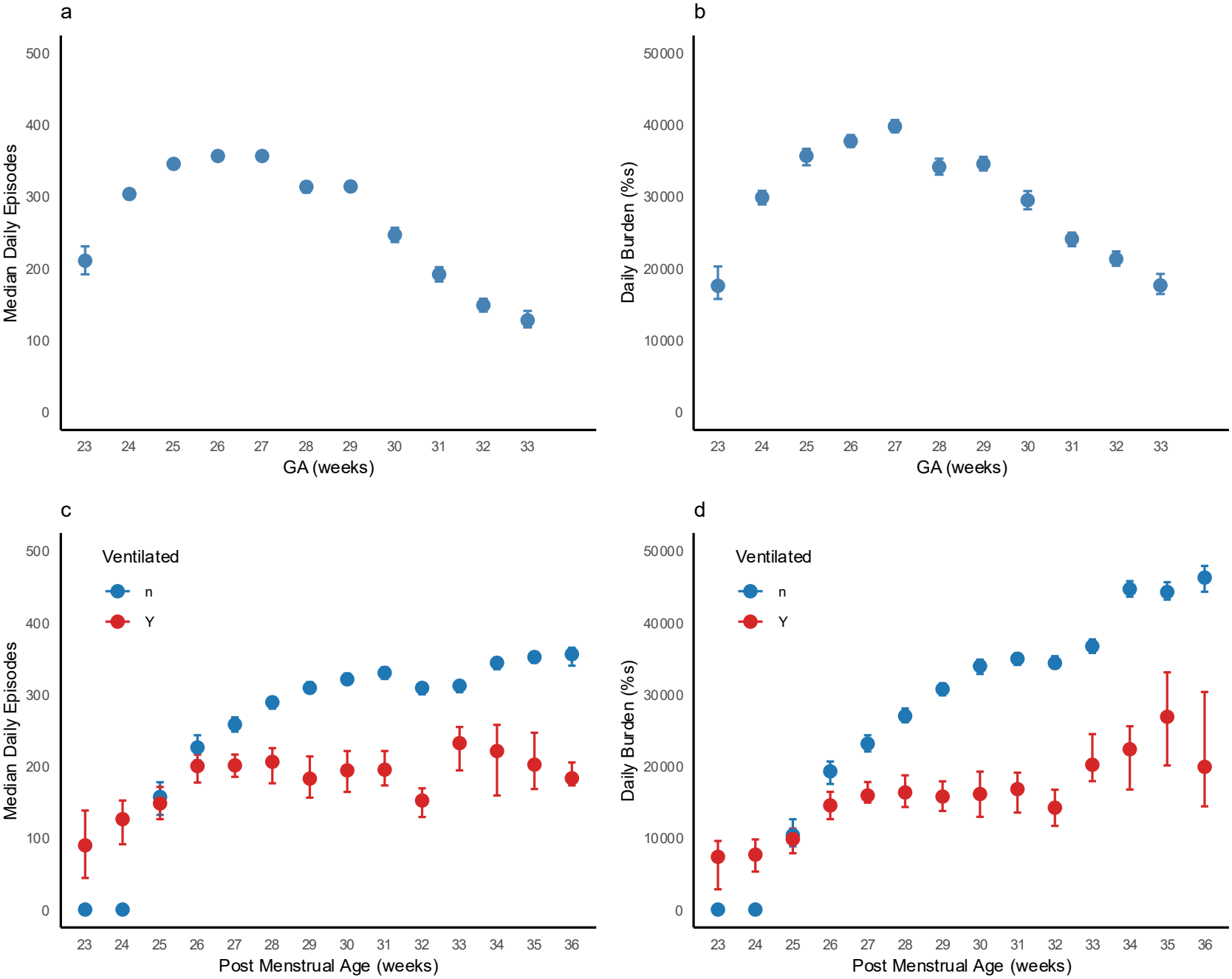
Characteristics of hyperoxia episodes. **a** Median daily hyperoxia episodes by GA. **b** Daily hyperoxia burden by GA. **c** Median daily hyperoxia episodes by PMA, by ventilation status. **d** Daily hyperoxia burden by PMA, by ventilation status. Points show medians and error bars show 95% confidence intervals estimated by cluster bootstrap with infants as the resampling unit. GA gestational age, PMA postmenstrual age.

Episodes of hyperoxia peaked at 26-27 weeks gestation. The pattern, with increasing PMA, was a progressive increase as opposed to the peak seen with hypoxia. The pattern was less pronounced for those supported with ventilation (Figure 4). Of 614,872 hypoxia episodes, 87,364 (14.2%) were followed by a hyperoxia episode within 60 seconds, and among these matched pairs the median rebound duration ratio was 1.8 (Q1 1.4, Q3 2.7), indicating that for this group of episodes, more time was spent hyperoxic than hypoxic.

## Discussion

This study examined the frequency of IH as well as hyperoxia in a large cohort of 1,803 infants with approximately 978,000 hours of recording with 0.13% missing data. This provided a total of 614,872 hypoxia episodes and 11,620,330 hyperoxia episodes. The algorithm enabled automated detection of intermittent hypoxia and hyperoxia, and visual inspection of a sample of detected episodes confirmed that their onset, extreme value and duration were accurately recorded. Sensitivity was not assessed.

These results demonstrate that IH occurs commonly in some preterm infants with numerous episodes per day. Episodes are generally brief and exhibit limited desaturation. These findings are consistent with other studies [15, 33]. There is a discernible pattern of increasing frequency with increasing PMA until 27 weeks after which there is a progressive decline. This phenomenon has previously been noted in a smaller study of 79 infants [18] but is supported by this larger study.

Previous studies have had varying definitions of IH regarding desaturation threshold and duration and have largely focussed on the frequency of episodes as an outcome measure. This study extends previous analysis by examining hypoxia burden as a composite, integrated measure that includes oxygen saturation and episode duration by calculating the area under the curve. Whether this statistic provides better correlation with outcomes than frequency of episodes alone remains to be determined.

There was a difference in the pattern of episodes with increasing PMA between those episodes accompanied by bradycardia and those that were not, however, it is difficult to draw any conclusions as the incidence was low. However, the variation in the pattern as seen with episodes with bradycardia is interesting. Although there was a significant association between the duration of episodes and the presence of bradycardia, the pattern of increasing episodes with increasing PMA was not seen. It is possible that there are varying mechanisms that produce IH. The less frequent episodes that are accompanied by bradycardia may be due to variations in respiratory control with apnoea or hypopnoea leading to hypoxia and reflex bradycardia. On the other hand, the more frequent episodes, not accompanied by bradycardia, may arise from variation in respiratory mechanics and reflect the evolution of lung disease.

Ventilation was associated with fewer episodes. This could be because ventilation eliminates apnoea; however, if that were the only mechanism then no episodes should be seen. Because episodes were still observed, this suggests an alternative mechanism such as that described by Esquer et al. [34] where forced expiration leads to loss of functional residual capacity which results in desaturation. This should be interpreted with caution, however, since ventilated infants differ from non-ventilated ones in maturity, illness severity and sedation.

Hyperoxia was more frequent than hypoxia for both daily episodes and daily burden. This likely reflects the normal oxygenation expected with maturation where many infants will have oxygen saturation above 95% in the absence of supplemental oxygen or respiratory support. Nevertheless, periods of hyperoxia were noted with PMA less than 30 weeks. Rebound hyperoxia occurred in 14.2% of hypoxia episodes with the following hyperoxia episode duration being longer (median ratio 1.8; Q1 1.4, Q3 2.7). The clinical significance of this is uncertain.

In addition, the study led to the development of physiological signal acquisition infrastructure and high-speed analysis methods. The ever-decreasing cost of high-performance computer hardware and the move by physiological monitor vendors towards developing signal acquisition systems will make this technology more widely available. This will not only enhance the research efforts of those groups specifically interested in physiological data but also provide additional data to complement clinical trials.

The major limitation of this study is its retrospective, observational, single-site design. Oxygen saturation was recorded with an 8 second averaging window that smooths the signal and can delay the detected start and end of episodes relative to their physiological timing. It may attenuate or underestimate event duration and depth. In May 2023 the bedside monitors changed from Masimo SET to Masimo Rainbow technology. The two platforms may differ in signal processing and in how they handle motion artefact and low perfusion. As a result, the sensitivity and specificity of hypoxia event detection may differ between the two periods. The final part of the 2014–2023 cohort was recorded on the newer platform, so this could introduce some heterogeneity over time that was not formally modelled. Validation was limited to visual inspection by a single author of 100 detected episodes each of hypoxia and hyperoxia. Because undetected periods were not reviewed, the proportion of episodes missed by the algorithm is unknown. A limitation of this study is that fraction of inspired oxygen data were not available; therefore, SpO_2_ values above 95% during supplemental oxygen (potential hyperoxia) could not be distinguished from those occurring in room air, which may be normal.

## Conclusion

This study describes the frequency, duration and severity of intermittent hypoxia and hyperoxia in a large cohort of preterm infants and supports the previously described patterns of IH with PMA. A major benefit has been the development of the necessary infrastructure to provide continuous recording of physiological signal data from multiple infants concurrently as well as the associated data storage, data integration with clinical datasets and automated analysis algorithms. Further work should include correlation of intermittent hypoxia with important short term clinical outcomes.

## Data Availability

All data produced in the present study are available upon reasonable request to the authors.

## Statements

### Author contributions

Robert Halliday Conceptualisation, methodology, software development, writing of the original draft, review, editing and final approval.

Murray Hinder: Conceptualisation, methodology, review, editing and final approval.

Sabrina Schaly: Methodology, writing, review, editing and final approval.

Alistair McEwan: Conceptualisation, writing, review, editing, supervision and final approval.

Mark Tracy: Conceptualisation, writing, review, editing, project administration, supervision and final approval.

### Funding / financial disclosure

The authors received no specific funding for this work.

### Competing interests

The authors have no competing interests to declare.

### Ethics approval and consent

The study was approved by the Sydney Children’s Hospitals Network Human Research Ethics Committee (2021/ETH00824). As the dataset was deidentified, individual patient consent was waived.

### Data availability

The datasets analysed during the current study are not publicly available because they comprise unit-record patient physiological and clinical data held under NSW Health data governance requirements and the conditions of approval of the Sydney Children’s Hospitals Network Human Research Ethics Committee (2021/ETH00824). De-identified data are available from the corresponding author on reasonable request, subject to approval by the Human Research Ethics Committee and the relevant data custodians.

## Acknowledgements

We acknowledge funding support from a PhD Australian Government Research Training Program (RTP) Scholarship awarded to Robert Halliday. The funders had no role in study design, data collection, data analysis, data interpretation, or writing of the manuscript.

## Notes

### Competing Interest Statement

The authors have declared no competing interest.

### Author Declarations

The Network Human Research Ethics Committee of the Sydney Children's Hospitals gave ethical approval or this work (2021/ETH00824).

### Summary of Updates

This new version corrects an error in the peak frequency count from 28 weeks PMA to 27 weeks. There was a typographical error that misplaced the decimal point in the rate ratio associated with bradycardia. The ratio now reads 8.30 (8.14 - 8.47) as opposed to 83.0. The charts and captions have been further clarified.

